# Refinement and evaluation of DSM5 4- and 7-level ordinal scales for post-stroke cognition: the UK-wide prospective R4VaD study

**DOI:** 10.64898/2026.12.28.26371648

**Authors:** Ellen V Backhouse, Martin Taylor-Rowan, Lisa J Woodhouse, Rosalind Brown, Terence J Quinn, Philip M Bath, John T O’Brien, Rachel Locherty, Fergus Doubal, Francesca Chappell, Hatice Ozkan, Louise Craig, Erika Manolo, Myriam Aissa, Amanda Buck, Camille Hutchinson, Shagufta Khan, Tracy Harris, Janice Irvine, Sandra Williams, Joanna M Wardlaw, the R4VaD collaborators

## Abstract

**Background:** Detailed cognitive assessment after stroke is resource-intensive and difficult to undertake at scale, where neurological deficits and remote follow-up may limit test completion. Use of different cognitive tests limits between-study comparisons. We developed four- and seven-level ordinal outcome measures informed by the Diagnostic and Statistical Manual of Mental Disorders 5^th^ Edition (DSM5-4L, DSM5-7L), incorporating routinely collected cognitive and clinical data to provide a pragmatic, low-burden approach to cognitive outcome ascertainment. We evaluated agreement with individual participant adjudication at research sites.

**Methods:** In the UK-wide R4VAD study of PSCI (n=2437), masked, central researchers assessed cognitive status at follow-up using validated tests and clinical information, mapped algorithmically to the DSM5-4L and DSM5-7L scales (ranging from normal cognition to death). In this pre-specified sub-study, trained researchers, masked to ordinal classifications, adjudicated 250 consecutive participants at seven sites using medical records and study cognitive data, accounting for potential confounders. We assessed agreement using quadratic weighted kappa and Bhapkar tests, and evaluated the impact of different data sources.

**Results:** Among 250 participants (mean age 70 years), incorporating additional data sources increased the number assigned a DSM5-4L score from 214 to 225, with a small reduction in weighted kappa (k=0.86 to 0.83). Agreement for the DSM5-7L was high (k=0.91). Exact agreement was 69–72% for the DSM5-4L and 67% for the DSM5-7L. Bhapkar tests indicated differences in marginal distributions, driven primarily by the DSM5-4L algorithm classifying some participants adjudicated as having normal cognition as having minor neurocognitive disorder.

**Conclusions:** The DSM5-4L and DSM5-7L scales offer a potentially scalable, low burden approach to cognitive classification using routinely collected research data, which may facilitate the inclusion of cognitive outcomes in large clinical trials and observational studies. The trade-off between maximising completeness and maintaining confidence in classification merits consideration, particularly in studies focusing on mild cognitive impairment. Further independent evaluation is warranted.

## INTRODUCTION

Stroke is a leading cause of dementia and the second commonest cause of death worldwide^1^. Risk of dementia doubles following stroke,^2^ and vascular cognitive impairment (VCI) is the second leading cause of dementia after Alzheimer’s disease.^3^ Even when mild, VCI affects patients’ functioning and independence,^4,5^ highlighting the critical need for accurate diagnosis, prognosis and timely intervention.

Cognitive outcome assessment in large multicentre observational studies and clinical trials presents several challenges. Comprehensive neuropsychological assessment and individual participant adjudication are resource-intensive and may not be feasible at repeated follow-ups in large study populations. Stroke related neurologic deficits may prevent patients from completing standard cognitive tests, even when cognitive function could otherwise be partially assessed.^6,7^ This can lead to missing or incomplete data, particularly among patients with more severe strokes, introducing potential bias into study results.^6,7^ Furthermore, large-scale or longitudinal studies often require remote testing, which precludes the use of in-person components of cognitive tests^8,9^ There is also limited consensus on the measurement of VCI, including post-stroke cognitive impairment (PSCI),^10^ with estimated prevalence varying according to the threshold for defined abnormalities and criteria used to define cognitive impairment.^11,12^ A standardised approach using cognitive and clinical data commonly collected in stroke studies may provide a practical alternative, reducing the burden of cognitive outcome ascertainment whilst maximising participant inclusivity.

As part of the Rates, Risks and Routes to Reduce Vascular Dementia (R4VAD) multicentre, prospective study of PSCI, we developed 4- and 7-level ordinal scales (DSM5-4L and DSM5-7L) to categorise PSCI, informed by the Diagnostic and Statistical Manual Of Mental Disorders 5^th^ Edition (DSM5)^13^ criteria for neurocognitive disorder, operationalised using cognitive test scores and other relevant research information^10^ Use of several tests might help overcome gaps in a single test, and facilitate harmonisation across studies^10,12^ as multiple cognitive tests can map their score levels to the DSM5 scales. Although the DSM approach is used less often in VCI, the DSM-5 framework provides ordered levels of cognitive impairment that reflect cognitive performance and functional consequences. Related approaches have been evaluated in other dementia fields^14,15^ and similar ordinal approaches incorporating cognitive and functional impairment have been used in regulatory frameworks for dementia, such as the U.S. Food and Drug Administration (FDA).^16^ The DSM5-4L and DSM5-7L ordinal approach has also been used as a cognitive outcome in existing clinical trials in stroke^17^ supporting its feasibility for this purpose. The conceptual framework also shares features with the recently updated VasCog-2-WSO VCID criteria^18^ and may provide a standardised ordinal approach for categorising cognitive outcomes in future clinical trials on PSCI or VCI (see Figure 1). The scales are intended as research outcome measures not as diagnostic instruments or tools for individual clinical decision making.

**Figure 1:**
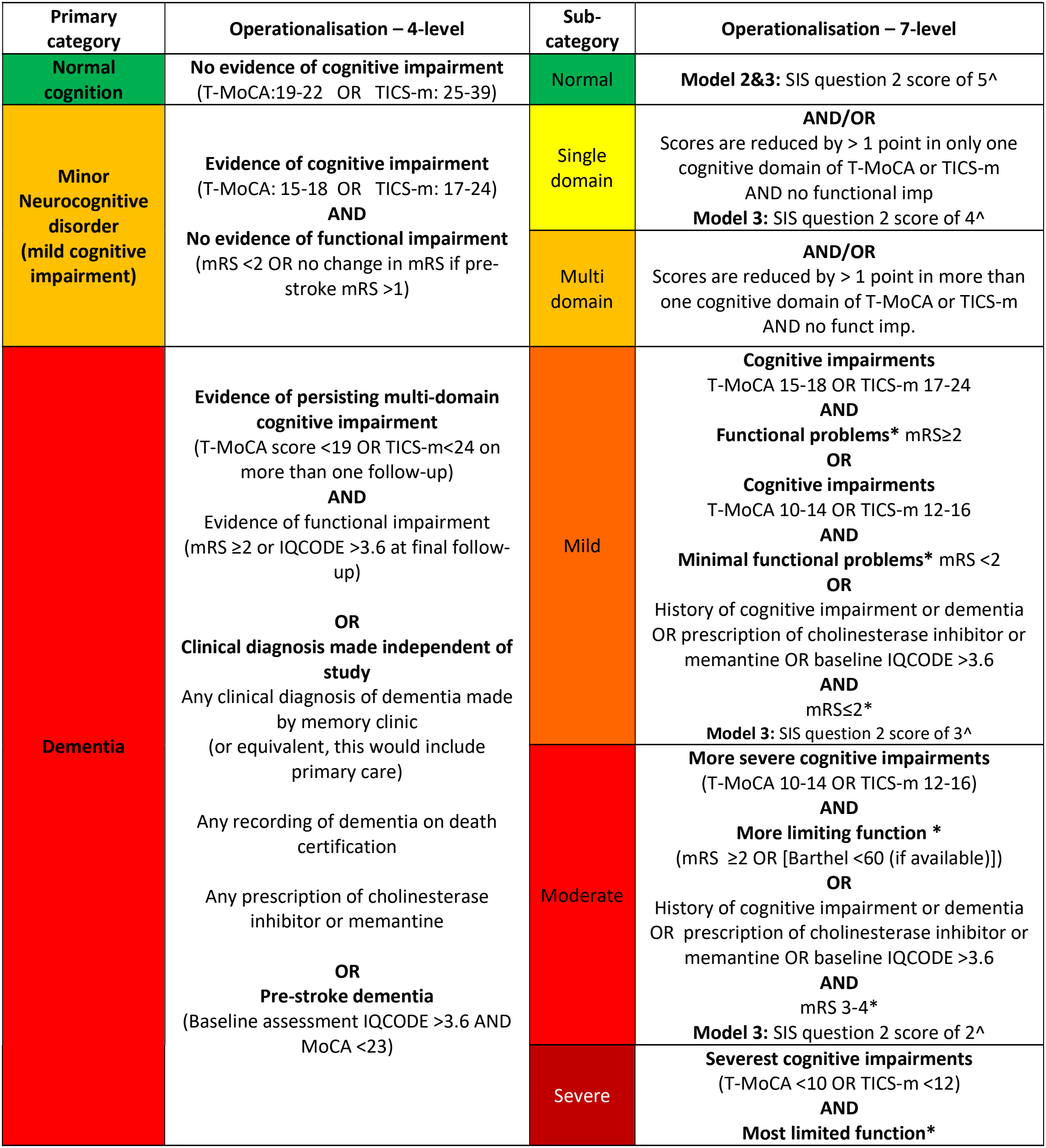
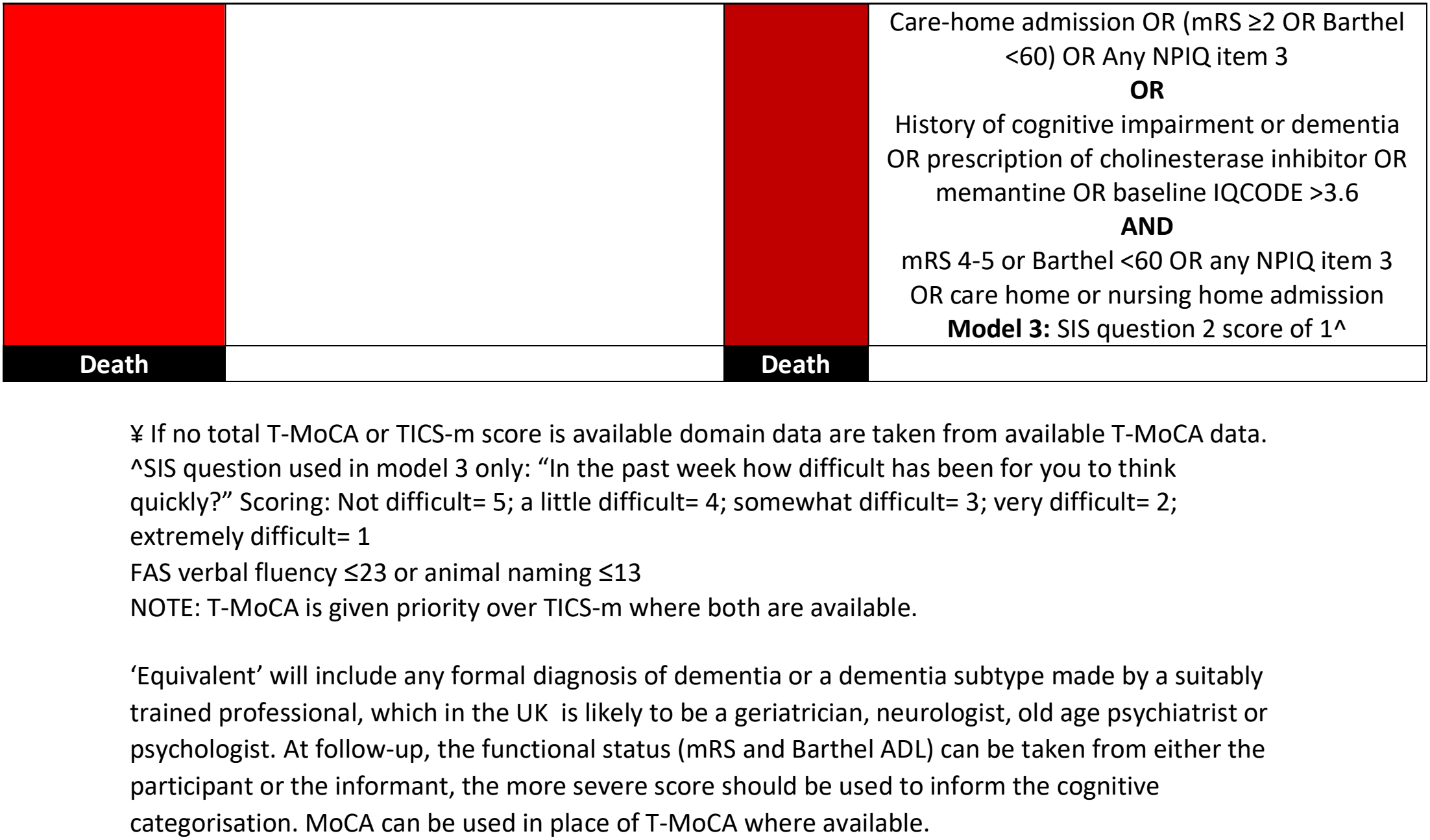
DSM5-4L and DSM5-7L cognition categories and operational definitions indicating how the three models described above were implemented. **\*Note that dependency (mRS) scores refer to functional impairment due to cognitive deficits rather than physical disability.** ¥ If no total T-MoCA or TICS-m score is available domain data are taken from available T-MoCA data. ^SIS question used in model 3 only: “In the past week how difficult has been for you to think quickly?” Scoring: Not difficult= 5; a little difficult= 4; somewhat difficult= 3; very difficult= 2; extremely difficult= 1 FAS verbal fluency ≤23 or animal naming ≤13 NOTE: T-MoCA is given priority over TICS-m where both are available. ‘Equivalent’ will include any formal diagnosis of dementia or a dementia subtype made by a suitably trained professional, which in the UK is likely to be a geriatrician, neurologist, old age psychiatrist or psychologist. At follow-up, the functional status (mRS and Barthel ADL) can be taken from either the participant or the informant, the more severe score should be used to inform the cognitive categorisation. MoCA can be used in place of T-MoCA where available.

Our primary aim was to evaluate whether the DSM5-4L and DSM5-7L ordinal scales could provide a pragmatic alternative to individual participant adjudication in large-scale stroke research by comparing algorithmically derived cognitive classifications with those assigned through detailed assessment at research sites in a subset of participants sequentially recruited to the R4VAD study. Specifically, we aimed to:

• Determine whether incorporating additional cognitive and clinical information increased the completeness of cognitive classification;

• Assess agreement between algorithm derived DSM5-4L and DSM5-7L scales and research site adjudication;

• Characterise the nature and patterns of disagreement between the scales and adjudicated classification and

• Assess the inter-rater reliability of the research site adjudication process.

## METHODS

We recruited 2437 participants with stroke or TIA with or without capacity from 53 sites into the R4VaD study between October 2018 and September 2022. Full details of R4VAD methods are in the published protocol^10^ and baseline data in the baseline paper and statistical analysis plan.^19^ In brief, participants were included if they were aged 18 or over, and diagnosed with an ischaemic stroke, intracerebral haemorrhage, or a transient ischaemic attack (TIA). Participants were excluded if they were not expected to survive for more than 12 weeks after stroke, had a subarachnoid haemorrhage, or a stroke mimic (e.g. brain tumour). This study is reported in accordance with the Strengthening the Reporting of Observational Studies in Epidemiology (STROBE) guidelines (see Supplementary materials).

Participants were assessed at baseline (between 24h and 6 weeks post-stroke) and short term (6±2 weeks post baseline, i.e. 4-14 weeks post-stroke) at sites. Central assessors performed structured follow-up at 1- and 2-years post-stroke by post and phone. Follow-ups included a purpose-designed multidomain cognitive, neuropsychiatric and clinical health assessment battery (for details see R4VAD protocol^10^) which included the Telephone Montreal Cognitive Assessment (T-MoCA),^9,20^ the Modified Telephone Interview for Cognitive Status (TICS-m),^21,22^ dependency (modified Rankin Scale, mRS),^23^ functioning (Barthel Index),^24^ frailty,^25^ anxiety^26^ and depression,^27,28^ fatigue,^29^ delirium^30^, Stroke Impact Scale (SIS),^31^ and information from informants (Informant Questionnaire on Cognitive Decline in the Elderly, IQCODE,^32^ Informant Neuropsychiatric Inventory Questionnaire, NPI-Q^33^).

The dementia adjudication described here was performed in a prespecified subsample of 250 (representing 10%) consecutively-recruited participants who were recruited from seven University Hospital sites named on the R4VaD Priority Programme in Vascular Dementia grant application. These sites had additional research nurse time funded on the grant and recruited large numbers of participants.

### DSM5-4 and 7L algorithms

The DSM5-4L algorithm consists of four levels, scoring 0 to 3, respectively indicating: normal cognition, minor neurocognitive disorder (previously called mild cognitive impairment), major neurocognitive disorder (dementia) and death. The DSM5-7L algorithm consists of seven levels, 0 to 6 respectively indicating: normal cognition, single domain minor neurocognitive disorder, multi-domain minor neurocognitive disorder, ‘mild’ major neurocognitive disorder, ‘moderate’ major neurocognitive disorder, ‘severe’ major neurocognitive disorder and death. Operationalisation of these algorithms is shown in Figure 1. These are operational research categories rather than formal DSM-5 diagnoses. Death is included as the least favourable category of the composite cognitive, functional and survival outcome, not as a cognitive state. Single and multidomain categories are study-defined groups of cognitive screening components rather than independently established neuropsychological domain impairments.

We examined three models for populating the DSM5-4 and DSM5-7L algorithm and compared each with the research site adjudication. The models incorporated progressively broader sources of cognitive information to determine whether this increased the number of participants who could be assigned a DSM5-4L or DSM5-7L score. Model 1 (Figure 1) used objective coordinator administered cognitive screening tests (T-MoCA and TICS-m), measures of dependency and functioning (mRS; Barthel Index), an informant questionnaire (the Neuropsychiatric Inventory

Questionnaire, NPI-Q, or Informant Questionnaire for Cognitive Decline in the Elderly, IQCODE) and medical and demographic information detailed on the study clinical record form including details of prescription of dementia medications, diagnosis of dementia by a doctor and type of accommodation at the time of the follow-up. Model 2 additionally incorporated scores on the verbal fluency tests (score of ≤23 on F, A, S or ≤13 on animal naming which are 1 SD from the normative value^34^) and any mention of dementia or cognition in the study clinical record form, either in the comments section or as a reason for stopping the assessment early. Model 3 additionally incorporated subjective cognitive measures: self-reported memory concerns (“Do you have any concerns about your memory?”) and the cognition-related item from the short form of the Stroke Impact Scale (SIS)^35^ (“In the past week how difficult was it for you to think quickly?”) See Figure 1 for further details of how the SIS was operationalised.

The algorithms were applied to data at 1 or 2 years depending on which was closest to the timing of the expert adjudication.

### Refinement of the DSM5-4 and DSM-7L algorithm

Initial testing of the DSM5-4 and DSM5-7L algorithms enabled refinement of the basic algorithm (Model 1). This process aimed to ensure that every possible participant could be assigned a cognitive status (rather than being ‘dropped’ if two test scores appeared conflicting), and to correct programming steps in the statistical algorithm. The revisions also ensured that the mRS (which predominantly reflects the physical consequences of stroke) did not take precedence over cognitive test results. For example, participants with a normal (low) mRS but very poor cognitive performance were initially classified as cognitively normal until cognitive results were given precedence. Also, where cognitive data were incomplete on one test e.g. MoCA, but there were data for relevant cognitive domains from other tests, then these latter data would be used to calculate a DSM5-7L 0-3 score.

During this process, we also examined concordance between cognitive scores, most notably the T-MoCA and TICS-m scores. Initial T-MoCA and TICS-m score cut-offs were inconsistent, the cut off on T-MoCA of 20/22 producing more classifications of impairment than the TICS-m. McNemar tests showed that participants were significantly more likely to score below the classification threshold on the T-MoCA compared to the TICS-m (1 year: x^2^(1)= 24.32, p<0.001; 2 year: x^2^(1)= 37.53, p<0.001, see supplementary Figure 1), leading to different DSM5-4 and DSM5-7L outcomes depending on which test was used. Thus, we specified the T-MoCA as the primary cognitive instrument and the TICS-m as a supportive measure and we reduced the T-MoCA cut off from 20 to 19, consistent with previous data in patients with stroke.^9,36^

### Research site adjudication process

We used data at sites to establish DSM5-4L status at one- or two-years following stroke in all 250 participants. The DSM5-7L scores were adjudicated for a subsample of 100 participants recruited in Edinburgh and Glasgow. The comparator was intended to represent detailed participant-level research assessment, not an independent clinical diagnostic reference standard.

Site level adjudication was performed across seven sites (Edinburgh, Glasgow, Leicester, University College London, Aberdeen, Kings College Hospital and Nottingham). Adjudicators were experienced in dementia diagnosis (medical or psychology backgrounds) and trained in the use of research site adjudication proforma developed and validated in other studies before use^37,38^ (see Supplementary materials). Adjudication was performed masked to the algorithm-based classifications.

For all adjudications, participant clinical case notes were evaluated at sites as well as examining all study-based cognitive assessments at all available time points up to two years post-stroke. Supplemental data included additional available non-study related case note data on cognition (e.g., cognitive tests administered by an Occupational Therapist or within a hospital or memory clinic setting as part of clinical care), evidence of a dementia diagnosis, prescription of dementia drugs, and healthcare case notes indicating issues with cognition. We applied the approach mooted in R4VaD that all available data should be used to reflect the reality that many participants post stroke have difficulty completing full tests. Via this approach, adjudicated diagnoses could be assigned for all participants even if cognitive test data were unavailable.

Research classifications of cognitive impairment were assigned conservatively: only consistent evidence of impairment (e.g. performance on cognitive testing that regularly fell below standardised thresholds for impairment), presence of a formal diagnoses of major or minor neurocognitive impairment established via a medical professional within clinical case-notes, or evidence of diagnosis based upon prescription drugs used solely to treat dementia, were adjudicated as impaired at one or two years.

Inter-rater reliability between dementia adjudicators was assessed at 2 sites (Glasgow and Edinburgh), which were selected because they were among the highest recruiting sites and the lead adjudicators at these sites had undertaken the largest number of adjudications. Two raters, masked to each other’s adjudicated outcomes, independently evaluated a subset of 20 participants and overall agreement was established.

### Statistical analysis

We assessed agreement between the research site adjudication and DSM5-4L and DSM5-7L algorithms using quadratic weighted Kappa evaluations with bootstrapped confidence intervals due to the uneven category frequencies. Exact agreement was calculated with and without deceased participants. Agreement analyses included participants with both algorithm-derived and research site adjudicated classifications for each model. Missing outcome data were not imputed. A Bhapkar test assessed whether the marginal distributions of paired categorical responses differed between research site adjudication and the study algorithms. Where Bhapkar test was significant, post-hoc McNemar tests with Holm correction were used to examine specific score-level disagreements between the algorithm and adjudication classifications. All statistical analyses were conducted using R Studio (version 2024.04.2).

## RESULTS

### Participant characteristics

Research site classifications were generated for 250 participants. The demographic characteristics and availability of cognitive test data of our subsample are presented in Table 1. Our subsample had a mean age of 70.0 (SD 13.3) and 108/250 (43%) were female. Mean MoCA score was 24.1/30 (SD 4.5) at baseline and mean T-MoCA score was 16.8/22 (SD 4.5) and 17.7/22 (2.8) at 1 and 2 years respectively. Mean NIHSS score at baseline assessment was 3.2 (SD 4.1, range 0-24), indicating a mild stroke population but representative of a UK unselected cohort.^19^ Compared to the total R4VaD cohort, participants in this subsample were older (70 years vs 68 years, p=0.02), but there were no differences in sex, mRS, NIHSS, baseline MoCA or symptoms of anxiety or depression between the two groups.

**Table 1:** Descriptive characteristics of 250 adjudication participants.

|  | Baseline |  | 1 year |  | 2 years |  |
|  | n |  | n |  | n |  |
|---|---|---|---|---|---|---|
| Age (y), mean | 250 | 70.02 (13.32) |  | - |  | - |
| Female | 250 | 108 (43.2) |  | - |  | - |
| Age at leaving education | 235 | 17.35 (3.68) |  | - |  | - |
| MRS | 249 |  | 232 |  | 211 |  |
| 0 |  | 137 (55.0) |  | 56 (24.1) |  | 60 (28.4) |
| 1 |  | 45 (18.1) |  | 66 (28.4) |  | 45 (21.3) |
| 2 |  | 27 (10.8) |  | 28 (12.1) |  | 27 (12.8) |
| 3 |  | 34 (13.7) |  | 28 (12.1) |  | 20 (9.5) |
| 4 |  | 6 (2.4) |  | 8 (3.4) |  | 6 (2.8) |
| 5 |  | 0 |  | 4 (1.7) |  | 1 (0.5) |
| 6 |  | 0 |  | 42 (18.1) |  | 52 (24.6) |
| NIHSS |  |  |  |  |  |  |
| At admission | 156 | 5.25 (5.84) [0-28] |  | - |  | - |
| At assessment | 235 | 3.21 (4.13) [0-24] |  | - |  | - |
| Barthel index | 195 | 94.26 (13.93) | 210 | 68.88 (41.52) | 195 | 64.39 (44.73) |
| **Cognition** |  |  |  |  |  |  |
| IQCODE | 70 | 3.19 (0.67) | 59 | 3.05 (1.09) | 46 | 3.24 (0.86) |
| MoCA | 178 | 24.05 (4.54) |  |  |  |  |
| T-MoCA | 216 | 17.14 (3.72) | 126 | 16.82 (4.51) | 149 | 17.65 (2.79) |
| TICS-m | 150 | 23.63 (5.09) | 129 | 27.57 (5.96) | 90 | 28.33 (4.41) |
| Verbal fluency |  |  |  |  |  |  |
| Letter F |  | - | 97 | 9.35 (4.74) | 104 | 8.56 (3.27) |
| Letter A |  | - | 126 | 9.68 (4.31) | 92 | 8.41 (3.91) |
| Letter S |  | - | 123 | 10.62 (4.86) | 90 | 9.33 (3.76) |
| Animals |  | - | 125 | 15.94 (8.21) | 90 | 19.01 (6.24) |
| Subjective memory complaints (Yes) |  | - | 194 | 113 (58.2) | 161 | 92 (57.1) |
| SIS memory question |  | - | 175 | 3.72 (1.08) | 147 | 3.86 (0.91) |
| History of memory problems, (Yes) | 237 | 51 (21.5) |  | - |  | - |
| History of dementia | 249 | 12 (4.8) |  | - |  | - |
| Cognitive impairment/ dementia diagnosis (Yes) |  |  | 63 | 4 (6.4) | 144 | 9 (6.3) |
| Prescribed dementia medication (Yes) | 249 | 3 (1.2) | 144 | 3 (2.1) | 104 | 4 (3.9) |
| **Mood** |  |  |  |  |  |  |
| PHQ | 200 | 5.68 (5.25) | 168 | 7.60 (5.27) | 143 | 6.35 (5.05) |
| GAD-7 | 201 | 3.90 (4.74) | 170 | 5.04 (4.68) | 145 | 4.31 (4.31) |
| **Vascular risk factors** |  |  |  |  |  |  |
| Hypertension, (yes) | 248 | 169 (68.1) | 194 | 136 (70.1) | 162 | 113 (69.8) |
| Diabetes, (yes) | 249 | 61 (24.5) | 194 | 52 (26.8) | 162 | 32 (19.8) |
| Ever smoked, (yes) | 243 | 147 (60.5) | 243 | 34 (14.0) | 180 | 18 (10.0) |

mRS: Modified Rankin Scale; NIHSS: National Institutes of Health Stroke Scale; IQCODE: Informant Questionnaire on Cognitive Decline in the Elderly; MoCA: Montreal Cognitive Assessment; T-MoCA: Montreal Cognitive Assessment Telephone; TICS-m: Modified Telephone Interview for Cognitive Status; SIS: Stroke impact scale; PHQ: Patient Health Questionnaire; GAD-7: General Anxiety Scale.

### Completeness of cognitive classification

Of the 250 participants, data at central follow-up was not available for 22 patients (17 were lost to follow-up, 4 withdrew and 1 declined follow-up). DSM5-4L scores were generated for 214 (Model 1), 221 (Model 2) and 225 (Model 3) out of 250 participants with an adjudicated-dementia diagnosis, respectively (Supplementary Figure 2). Insufficient data were available to calculate the cognitive score in 14 (Model 1), 7 (Model 2) and 3 (Model 3) participants (Supplementary Figure 2) indicating that use of additional data sources increased the number that could be assigned a DSM5-4L or DSM5-7L score.

### DSM5-4L validity and agreement

Distribution of scores according to research site adjudication and the 3 model algorithms are shown in Table 2.

**Table 2:** Distribution and agreement of DSM5-4L classifications according to the research site adjudication at site and the DSM5-4L algorithms based on centrally collected data.

| DSM5-4L score | **Model 1:** T-MoCA, TICS-m, mRS, IQCODE, prescription of dementia drugs, diagnosis of dementia by a doctor, Barthel index, accommodation at time of follow up, NPI-Q. |  | **Model 2:** Model 1 + dementia/cognition as reason for stopping assessment, dementia mentioned in comments section verbal fluency |  | **Model 3:** model 2 + memory and thinking question and SIS |  |
|  | Research site adjudication | DSM5-4L algorithm | Research site adjudication | DSM5-4L algorithm | Research site adjudication | DSM5-4L algorithm |
|  | n (%) | n (%) | n (%) | n (%) | n (%) | n (%) |
|---|---|---|---|---|---|---|
| 0 (normal cognition) | 116 (54) | 79 (37) | 120 (54) | 79 (36) | 123 (55) | 79 (35) |
| 1 (Minor NCD) | 19 (9) | 40 (19) | 20 (9) | 45 (20) | 21 (9) | 46 (21) |
| 2 (Major NCD) | 29 (14) | 45 (21) | 31 (14) | 47 (21) | 31 (14) | 50 (22) |
| 3 (deceased) | 50 (23) | 50 (23) | 50 (23) | 50 (23) | 50 (22) | 50 (22) |
| Total | 214 (100) | 214 | 221 (100) | 221 (100) | 225 (100) | 225 (100) |
| Weighted kappa (95%CI) | 0.86 (0.81-0.90) |  | 0.85 (0.79-0.89) |  | 0.83 (0.78-0.88) |  |
| p | <0.001 |  | <0.001 |  | <0.001 |  |
| Unable to calculate | 0 | 36 | 0 | 29 | 0 | 25 |
| Lost to follow-up | 0 | 17 | 0 | 17 | 0 | 17 |
| Withdrawn | 0 | 4 | 0 | 4 | 0 | 4 |
| Declined follow-up | 0 | 1 | 0 | 1 | 0 | 1 |
| Not enough data to calculate score | 0 | 14 | 0 | 7 | 0 | 3 |

#### Comparison of DSM5-4L scores determined by research site adjudication vs the DSM5-4L algorithms

Weighted Kappa statistics comparing the research site adjudication with the DSM5-4L algorithms ranged from 0.83-0.86 (Table 2), indicating excellent agreement. Exact agreement was observed for 154/214 (72%) participants for model 1, 156/221 (71%) for model 2, and 156/225 (69%) for model 3; most disagreements were limited to one adjacent category. Excluding the 50 deceased participants in each model, exact agreement was 104/164 (63%), 106/171 (62%) and 106/175 (61%) for Models 1-3 respectively.

However, the Bhapkar tests indicated that the marginal distributions of scores differed significantly between the DSM5-4L algorithm and the site-adjudicated ratings (model 1: chi-squared = 37.4, df = 3, p<0.0001; model 2: chi-squared = 42.4, df = 3, p<0.0001; model 3: chi-squared = 46.3, df = 3, p<0.0001).

McNemar post hoc tests were used to determine which score pairs contributed to the Bhapkar test’s detected differences in all models. These showed a difference between scores 0 (adjudication) and 1 (algorithm) in all models (Holm adjusted p values: Model 1 p<0.01, model 2 p<0.001, model 3 p<0.001) and a difference between scores 0 (adjudication) and 2 (algorithm) in model 2 (p=0.04) and model 3 (p=0.01), consistent with the distributions shown in Table 2 where the most disagreements occur at the more normal end of the score (Figure 2).

**Figure 2:**
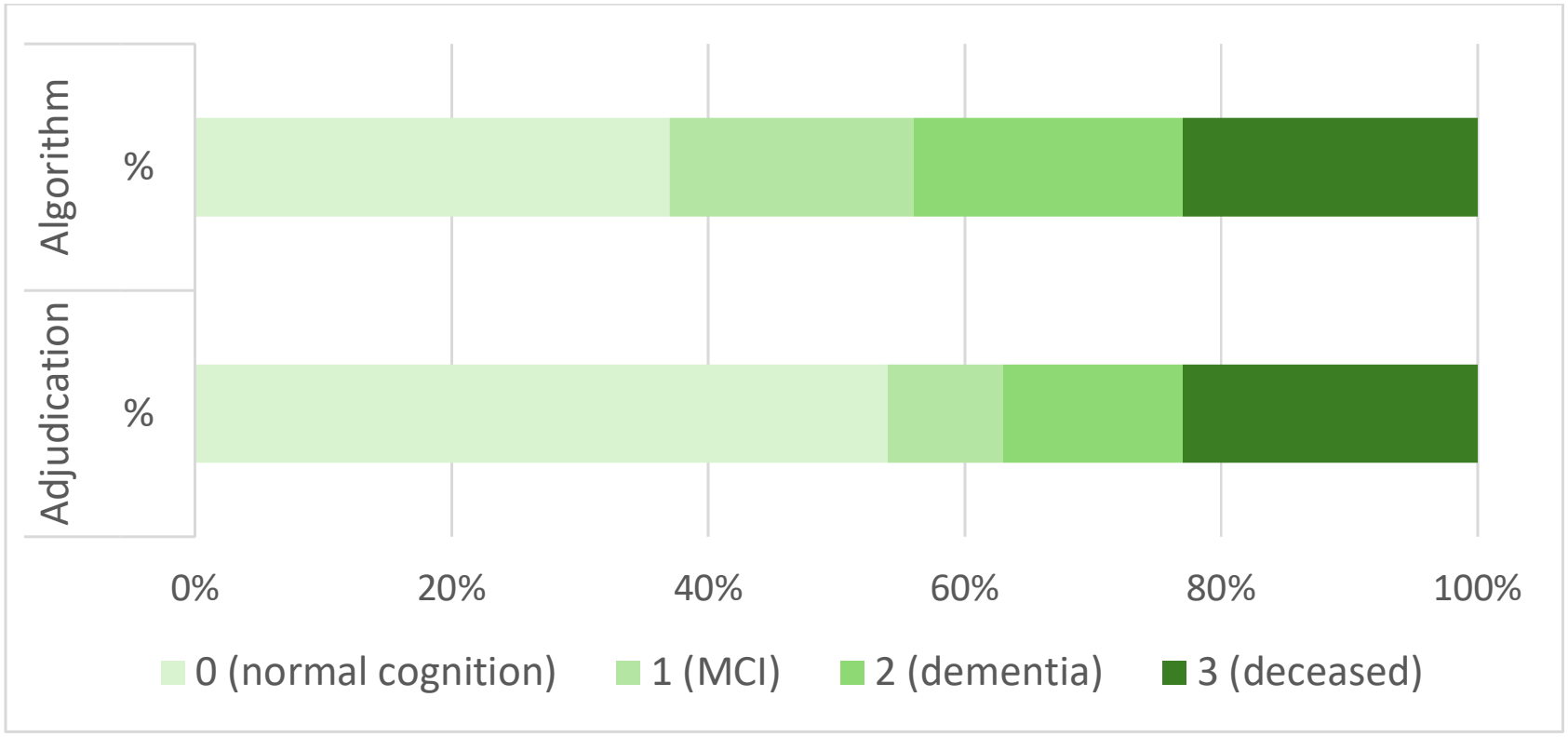
Distribution of DSM5-4L scores according to the study algorithm (model 1) and research site adjudication.

### DSM5-7L agreement

DSM5-7L scores were determined in a subset of 100 participants (Supplementary Figure 2). However, due to data availability and the small number of participants in the higher (worse cognition) DSM5-7L categories, we only examined model 1. Distribution of scores according to research site adjudication and the algorithm are shown in Table 3.

**Table 3:** Comparison of the distribution of DSM5-7L scores according to the research site adjudication and the DSM5-7L algorithms.

| DSM5-7L score | **Model 1:** T-MoCA, TICS-m, mRS, IQCODE, prescription of dementia drugs, diagnosis of dementia by a doctor, Barthel index, accommodation at time of follow up, NPI-Q. |  |
|  | Research site adjudication | DSM5-7L algorithm* |
|  | n (%) | n (%) |
|---|---|---|
| 0 | 45 (45) | 30 (30) |
| 1 | 5 (5) | 9 (9) |
| 2 | 8 (8) | 9 (9) |
| 3 | 8 (8) | 15 (15) |
| 4 | 9 (9) | 11 (11) |
| 5 | 5 (5) | 6 (6) |
| 6 | 20 (20) | 20 (20) |
| Total | 100 (100) | 100 (100) |

#### Comparison of DSM5-7L scores determined by research site adjudication vs the DSM5-7L algorithms

The weighted Kappa statistic comparing the expert adjudication and the DSM5-7L algorithm model 1 indicated excellent agreement (K=0.91, 95%CI=0.86-0.95, p<0.0001). Exact agreement was observed for 67/100 (67%) participants, with most disagreements limited to one adjacent category. Excluding the 20 deceased participants, exact agreement was 47/80 (59%).

Similar to the DSM5-4L analysis, the Bhapkar test showed a difference in marginal distributions across categories (Chi-squared=21.7, df=6, p=0.001). Disagreements occurred predominantly at the mild end of the score (Table 3, Figure 3), although none of the individual pairwise McNemar comparisons between adjacent score categories remained after Holms correction (adjusted p>0.05), meaning that although there was evidence of an overall difference in the distribution of scores between the two approaches, post-hoc analyses did not identify a specific adjacent score-level comparison accounting for this difference.

**Figure 3:**
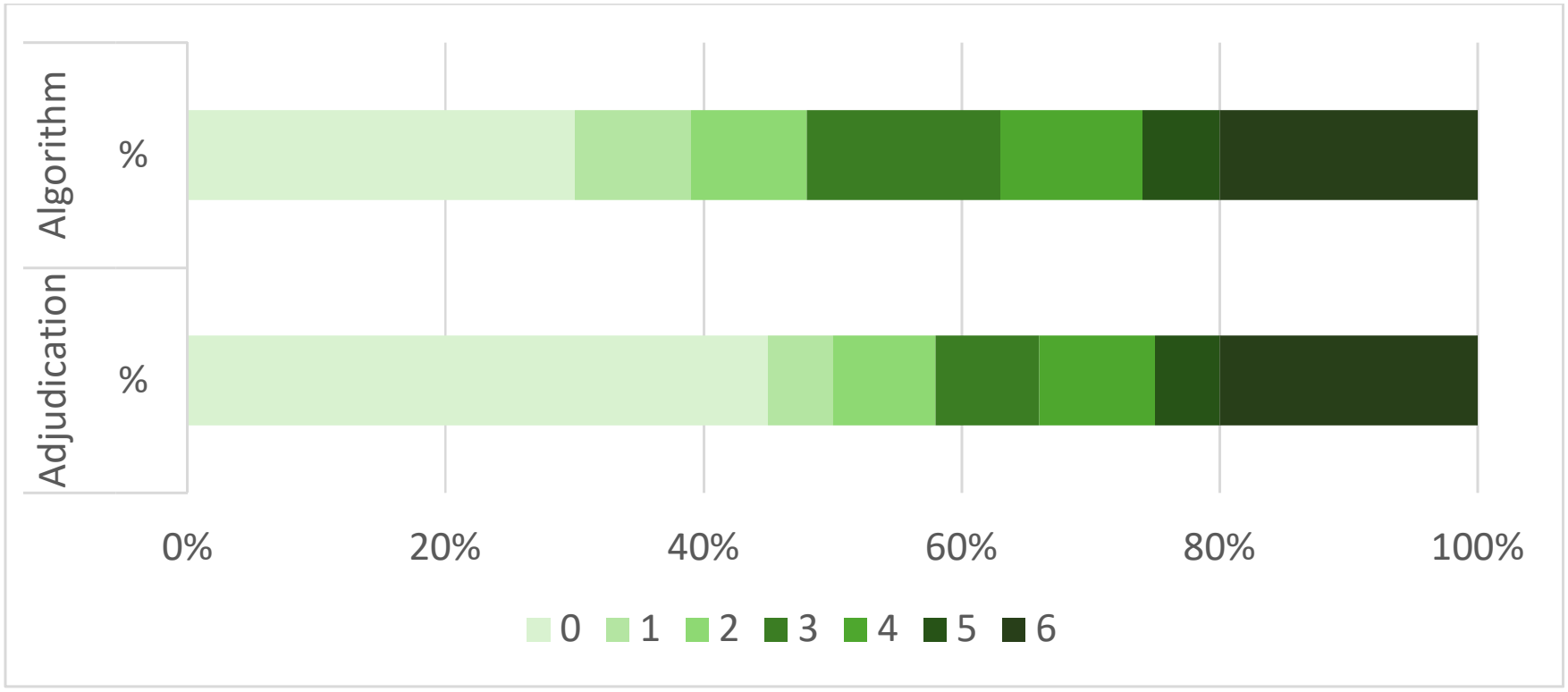
Distribution of DSM5-7L scores according to the study algorithm and research site adjudication.

### Research site adjudication inter-rater reliability

Inter-rater agreement between dementia adjudicators was substantial with 17/20 (85%) adjudications matching and a weighted kappa of 0.70 (95%CI=0.26-1.00, p=0.001).

## DISCUSSION

We found overall agreement between centrally collected algorithmically derived DSM5-4L and DSM5-7L scores and research site adjudication, supporting the potential use of these scales as pragmatic, low burden cognitive outcome measures in large-scale stroke research. Most patients could be assigned a DSM5-4L and DSM5-7L status by using additional information beyond traditional cognitive test scores. Importantly, most disagreements were only across one scale point and at the more normal end of the scale. These findings demonstrate the feasibility of deriving cognitive outcomes from routinely collected research data, without the need for detailed individual participant adjudication at research sites.

Our approach draws on the DSM-5 conceptual framework to classify post-stroke cognitive outcomes for research purposes.^13,15^ Unlike older diagnostic definitions, which placed greater emphasis on memory impairment, DSM-5 recognises impairment across different cognitive domains, which is particularly relevant to VCI and PSCI, where executive dysfunction and impairment in other cognitive domains may be prominent. ICD-11 has adapted a broadly similar approach. Our approach has several advantages. It utilises cognitive and clinical data commonly collected in stroke research, minimising the need for additional assessments and making cognitive outcome ascertainment feasible at scale. By incorporating data from multiple sources, it reduces reliance on individual cognitive tests that may be difficult for stroke patients to complete. It distinguishes operational categories at the milder end of cognitive impairment and incorporates death as a separate outcome category, recognising the importance of survival in stroke trials. Furthermore, various cognitive assessments can be mapped onto the scales, potentially facilitating harmonisation across research protocols and meta-analysis. Finally, the ordinal structure allows for analysis using ordinal statistics which increase statistical power.^39^

The high weighted kappa agreement between the DSM5-4L and DSM5-7L algorithms and research site adjudication should be interpreted alongside the lower exact agreement and systematic differences in the overall distribution of classifications identified by the Bhapkar tests. Post-hoc analyses revealed a consistent upward shift in scoring (i.e. worse cognition) by the DSM5-4L algorithm relative to the research site adjudication. This was primarily driven by participants classified as having minor neurocognitive disorder (score 1) by the algorithm but normal cognition (score 0) by the adjudication. For example, in Model 1, 54% were classified as normal by adjudication compared with 37% by the algorithm. Similar difficulties in distinguishing normal cognition from minor neurocognitive disorder have been reported in the Nor-COAST study, where prevalence varied substantially according to the diagnostic method used.^40^ This is important because an approach that classifies more participants as having minor neurocognitive disorder may increase sensitivity to subtle cognitive impairment but risks over-classifying normal variation as impairment. Such differences may influence prevalence estimates, associations with risk factors and estimates of treatment effects. Similarly, disagreements for the DSM5-7L algorithm occurred predominantly towards the more cognitively normal end of the scale and were generally limited to one adjacent category. However, the absence of significant pairwise comparisons does not exclude systematic differences in classification.

Importantly neither adjudication or the DSM5 algorithm can be assumed to represent a definitive gold standard. Research site adjudication incorporates clinical judgement and information from multiple sources, but may be influenced by the availability and interpretation of those data. In contrast, the algorithm applies prespecified criteria consistently across participants but is influenced by the thresholds used to define cognitive impairment. The observed disagreement therefore does not establish which method more accurately classifies cognitive impairment, but highlights the difficulty in distinguishing normal cognition from minor neurocognitive disorder after stroke. This may be particularly relevant in stroke populations, where cognitive profiles are heterogenous and deficits may be subtle or domain-specific.

Differences in the handling of cognitive test results provide one possible explanation for the observed disagreement. Several participants classified as having minor neurocognitive disorder (score 1) by the algorithm but normal cognition (score 0) by the research site adjudication scored below the classification threshold on the T-MoCA whilst remaining above the threshold on the TICS-m. The algorithm specified the T-MoCA as the primary cognitive measure, whereas adjudication took a more conservative approach to discordant test results and considered only those with a consistent deficit across both tests as cognitively impaired (see supplementary materials). Although lowering the T-MoCA threshold from 20 to 19 reduced some discrepancies, disagreement remained. This may partly reflect differences between the instruments, since the T-MoCA assess a broader range of cognitive domains, including executive function and attention, whereas the TICS-m places greater emphasis on memory. Given the prominence of executive dysfunction in VCI and PSCI, a normal TICS-m score should therefore not necessarily be interpreted as excluding cognitive impairment when deficits are evident on other cognitive measures.

Incorporating these variables in model 2 and model 3 enabled us to generate scores for an additional 7 and 4 participants respectively. Although these additions increased completeness of cognitive outcome ascertainment, they also reduced agreement with research site adjudication, possibly because the mRS and Barthel’s orientation towards physical impairments after stroke confounds the assessment of cognitive impairments, or because subjective cognitive complaints may be more strongly associated with mood disorder than with objective cognitive performance.^41^ This highlights a potential trade-off between maximising participant inclusivity through the use of all available data and maintaining confidence in cognitive classification. The relative importance of these may depend on the aims of the study and the anticipated severity of cognitive impairment in the study population. However, these models were exploratory and, given the small number of participants with additional data, further evaluation in larger samples is needed.

## Strengths and limitations

Our DSM5-4 and DSM5-7L algorithms were compared with detailed individual participant adjudication at research sites. A major strength of the research site adjudication approach is that it allows for a research classification to be generated for almost all participants, maximising participant inclusivity and statistical power. However, adjudication may be subjective and influenced by the availability of relevant data. Furthermore, because the adjudication incorporated centrally collected cognitive tests results that also contributed to the algorithms (albeit interpreted independently and operationalised differently), agreement may have been overestimated through incorporation bias. Neither approach included an independent comprehensive neuropsychological assessment, which would be difficult to undertake in large-scale stroke studies.

Although fixed cognitive test thresholds allow for consistency in classification, they do not fully account for differences in age and education. The distinction between single and multidomain impairment provides greater granularity in cognitive outcome classification, although these categories are based on components of brief cognitive assessments rather than detailed domain-specific neuropsychological testing with established normative thresholds. Similarly, the mRS and Barthel Index provide useful information on functional status, although it can be difficult to distinguish the relative contribution of cognitive and physical impairment to dependency after stroke. The inclusion of death enables both cognition and survival to be considered with a single outcome measure which is particularly relevant to clinical trials, although its inclusion may have increased the weighted kappa values as agreement for deceased participants were concordant by definition. These limitations should be considered in the context of intended use of the scales as research outcome measures rather than clinical diagnostic tools.

## Implications

Our findings support the use of the DSM5-4L and DSM5-7L scales as pragmatic, standardised cognitive outcome measures for stroke research. In large scale stroke studies, the use of centrally applied algorithms could reduce the need for individual site adjudication and allow consistent classification of cognitive outcomes across sites and follow up periods. This may facilitate the inclusion of cognitive outcomes in large clinical trials and observational studies, where the resources required for detailed cognitive assessment may otherwise limit the number and range of participants assessed. However, the approach to cognitive outcome ascertainment should reflect the study aims with more detailed assessment potentially preferable where distinguishing normal cognition from mild cognitive impairment is particularly important. Further work is needed to establish whether the scales perform similarly in other stroke populations and using different cognitive assessments, and whether they are sensitive to changes in cognition over time and in response to treatment.

## Conclusion

DSM5-4 and DSM5-7L ordinal scales offer a potentially scalable, low burden approach to cognitive outcome ascertainment using data commonly collected in stroke research. Incorporating multiple sources of information reduces the impact of missing cognitive test data, although the balance between maximising completeness and maintaining confidence in classification, particularly at the milder end of cognitive impairment, warrants consideration. Further independent validation is needed to establish wider applicability.

## Data Availability

Access requests are considered by the R4VaD Data Governance Committee; contact the corresponding author.

## Acknowledgements

We thank the participants of R4VaD and their families who have contributed to this research. We also thank the NIHR Clinical Research Network’s Stroke and Dementia and Neurodegenerative Diseases teams for help with recruitment

## Ethical approval

R4VaD was approved by Ethics Committees in Scotland (Research Ethics Committee A; Ref number 18/SS/055), England (Health Research Authority), Wales (Health and Care Research) and Northern Ireland (all Northeast Newcastle and North Tyneside 1; Ref number 18/NE/0150). All participants, or their appropriate relative, carer or guardian, and informants, gave written informed consent.

## References

1. World Health Organization. The top 10 causes of death. In: WHO; 2020.

2. Kuźma E., Lourida L., Moore SF., Levine DA., Ukoumunne OC., DJ. L. Stroke and dementia risk: a systematic review and meta-analysis. Alz Dementia. 2018;14:1416–1426.

3. Sachdev PS, Bentvelzen AC, Gustafson D, Hansra GK, Hosoki S, Jiang J, et al. Vascular Cognitive Impairment and Dementia: Clinical Features, Neuropathology, and Biomarkers. J Am Coll Cardiol. 2026;87:52–76. doi: 10.1016/j.jacc.2025.11.008

4. El Husseini N, Katzan IL, Rost NS, Lehman Blake M, Byun E, Pendlebury ST, et al. Cognitive impairment after ischemic and hemorrhagic stroke: a scientific statement from the American Heart Association/American Stroke Association. Stroke. 2023;54:e272–e291.

5. McHutchison CA., Cvoro V., Makin S., Chappell FM., Shuler K., JM. W. Functional, cognitive and physical outcomes 3 years after minor lacunar or cortical ischaemic stroke. J Neurol Neurosurg Psychiatry. 2019;90:436–443.

6. Wall KJ, Isaacs ML, Copland DA, Cumming TB. Assessing cognition after stroke. Who misses out? A systematic review. Int J Stroke. 2015;10:665–671. doi: 10.1111/ijs.12506

7. Elliott E, Drozdowska BA, Taylor-Rowan M, Shaw RC, Cuthbertson G, Quinn TJ. Who is classified as untestable on brief cognitive screens in an acute stroke setting? Diagnostics (Basel). 2019;9. doi: 10.3390/diagnostics9030095

8. Quinn TJ, Elliott E, Langhorne P. Cognitive and mood assessment tools for use in stroke. Stroke. 2018;49:483–490. doi: 10.1161/strokeaha.117.016994

9. Pendlebury ST, Welch SJ, Cuthbertson FC, Mariz J, Mehta Z, Rothwell PM. Telephone assessment of cognition after transient ischemic attack and stroke: modified telephone interview of cognitive status and telephone Montreal Cognitive Assessment versus face-to-face Montreal Cognitive Assessment and neuropsychological battery. Stroke. 2013;44:227–229. doi: 10.1161/strokeaha.112.673384

10. Wardlaw JM., Doubal F., Brown R., Backhouse E., Woodhouse L., Bath P., et al. Rates, risks and routes to reduce vascular dementia (R4vad), a UK-wide multicentre prospective observational cohort study of cognition after stroke: Protocol. Eur Stroke J. 2021;6:89–101.

11. Pendlebury ST, Mariz J, Bull L, Mehta Z, Rothwell PM. Impact of different operational definitions on mild cognitive impairment rate and MMSE and MoCA performance in transient ischaemic attack and stroke. Cerebrovasc Dis. 2013;36:355–362. doi: 10.1159/000355496

12. Sachdev PS, Lo JW, Crawford JD, Mellon L, Hickey A, Williams D, al e. STROKOG (stroke and cognition consortium): an international consortium to examine the epidemiology, diagnosis, and treatment of neurocognitive disorders in relation to cerebrovascular disease. Alzheimers Dement (Amst). 2017;7:11–23.

13. American Psychiatric Association. *Diagnostic and statistical manual of mental disorders: DSM-5*. American psychiatric association Washington, DC; 2013.

14. Eramudugolla R, Mortby ME, Sachdev P, Meslin C, Kumar R, Anstey KJ. Evaluation of a research diagnostic algorithm for DSM-5 neurocognitive disorders in a population-based cohort of older adults. Alzheimers Res Ther. 2017;9:15. doi: 10.1186/s13195-017-0246-x

15. Sachdev PS, Blacker D, Blazer DG, Ganguli M, Jeste DV, Paulsen JS, Petersen RC. Classifying neurocognitive disorders: the DSM-5 approach. Nat Rev Neurol. 2014;10:634–642. doi: 10.1038/nrneurol.2014.181

16. U.s. Food and Drug Administration. Early Alzheimer’s Disease: Developing Drugs for treatment: Draft Guidance for industry. In: Silver Spring, MD: U.S. Food and Drug Administration; 2024.

17. Wardlaw JM, Woodhouse LJ, Mhlanga II, Oatey K, Heye AK, Bamford J, et al, Group LIT-I. Isosorbide mononitrate and cilostazol treatment in patients with symptomatic cerebral small vessel disease: The Lacunar Intervention Trial-2 (LACI-2) randomized clinical trial. JAMA Neurol. 2023;80:682–692. doi: 10.1001/jamaneurol.2023.1526

18. Sachdev PS, Bentvelzen AC, Kochan NA, Jiang J, Hosoki S, Koncz R, et al. Revised diagnostic criteria for vascular cognitive impairment and dementia-The VasCog-2-WSO Criteria. JAMA Neurol. 2025;82:1103–1112. doi: 10.1001/jamaneurol.2025.3242

19. Bath PM, Backhouse EV, Brown R, Woodhouse LJ, Haywood LJ, Doubal FN, et al. Rates, risks and routes to reduce vascular dementia (R4VaD), a UK-wide multicentre prospective observational cohort study of cognition after stroke: baseline data and statistical analysis plan (ISRCTN18274006). Cerebrovasc Dis Extra. 2026.

20. Nasreddine ZS, Phillips NA, Bédirian V, Charbonneau S, Whitehead V, Collin I, et al. The Montreal Cognitive Assessment, MoCA: a brief screening tool for mild cognitive impairment. J Am Geriatr Soc. 2005;53:695–699.

21. Brandt J, Spencer M, Folstein M. The telephone interview for cognitive status. Neuropsychiatry Neuropsychol Behav Neurol. 1988;1:111–117.

22. De Jager CA, Budge MM, Clarke R. Utility of TICS-M for the assessment of cognitive function in older adults. Int J Geriatr Psychiatry. 2003;18:318–324.

23. Bonita R, Beaglehole R. Recovery of motor function after stroke. Stroke. 1988;19:1497–1500.

24. Quinn TJ, Langhorne P, Stott DJ. Barthel index for stroke trials: development, properties, and application. Stroke. 2011;42:1146–1151.

25. Rockwood K, Song X, MacKnight C, Bergman H, Hogan DB, McDowell I. A global clinical measure of fitness and frailty in elderly people. CMAJ. 2005;173:489–495.

26. Williams N. The GAD-7 questionnaire. Occup Med. 2014;64:224–224.

27. Zung WWK. Zung self-rating depression scale and depression status inventory. In: Assessment of depression. Springer; 1986:221–231.

28. Levis B, Benedetti A, Thombs BD. Accuracy of Patient Health Questionnaire-9 (PHQ-9) for screening to detect major depression: individual participant data meta-analysis. BMJ. 2019;365.

29. Mendoza TR, Wang XS, Cleeland CS, Morrissey M, Johnson BA, Wendt JK, et al. The rapid assessment of fatigue severity in cancer patients: use of the Brief Fatigue Inventory. Cancer. 1999;85:1186–1196.

30. Bellelli G, Morandi A, Davis DHJ, Mazzola P, Turco R, Gentile S, et al. Validation of the 4AT, a new instrument for rapid delirium screening: a study in 234 hospitalised older people. AANGAH. 2014;43:496–502.

31. Duncan PW, Wallace D, Lai SM, Johnson D, Embretson S, Laster LJ. The stroke impact scale version 2.0. Evaluation of reliability, validity, and sensitivity to change. Stroke. 1999;30:2131–2140. doi: 10.1161/01.str.30.10.2131

32. Jorm AF. The Informant Questionnaire on cognitive decline in the elderly (IQCODE): a review. Int Psychogeriatr. 2004;16:275–293.

33. Kaufer DI, Cummings JL, Ketchel P, Smith V, MacMillan A, Shelley T, et al. Validation of the NPI-Q, a brief clinical form of the Neuropsychiatric Inventory. J Neuropsychiatr Clin Neurosci. 2000;12:233–239.

34. Tombaugh TN, Kozak J, Rees L. Normative data stratified by age and education for two measures of verbal fluency: FAS and Animal Naming. Arch Clin Neuropsychol. 1999;14:167–177. doi: 10.1016/S0887-6177(97)00095-4

35. MacIsaac R, Ali M, Peters M, English C, Rodgers H, Jenkinson C, et al. Derivation and validation of a modified short form of the Stroke Impact Scale. J Am Heart Assoc. 2016;5. doi: 10.1161/jaha.115.003108

36. Zietemann V, Kopczak A, Müller C, Wollenweber FA, Dichgans M. Validation of the Telephone Interview of Cognitive Status and Telephone Montreal Cognitive Assessment against detailed cognitive testing and clinical diagnosis of mild cognitive impairment after stroke. Stroke. 2017;48:2952–2957. doi: 10.1161/strokeaha.117.017519

37. Taylor-Rowan M, Hafdi M, Drozdowska B, Elliott E, Wardlaw J, Quinn TJ. Physical and brain frailty in ischaemic stroke or TIA: Shared occurrence and outcomes. A cohort study. Eur Stroke J. 2023;8:1011–1020. doi: 10.1177/23969873231186480

38. Hafdi M, Taylor-Rowan M, Drozdowska B, Elliott E, McGuire L, Richard E, et al. Prediction of dementia using CT imaging in stroke (PRODUCTS). Eur Stroke J. 2025;10:978–987. doi: 10.1177/23969873251325076

39. Bath P. Calculation of sample size for stroke trials assessing functional outcome: comparison of binary and ordinal approaches: The Optimising Analysis of Stroke Trials (OAST) collaboration. Int J Stroke. 2008;3:78–84. doi: 10.1111/j.1747-4949.2008.00184.x

40. Munthe-Kaas R, Aam S, Ihle-Hansen H, Lydersen S, Knapskog AB, Wyller TB, al e. Impact of different methods defining post-stroke neurocognitive disorder: The Nor-COAST study. Alzheimers Dement. 2020;6:e12000. doi: 10.1002/trc2.12000

41. van Rijsbergen MWA, Mark RE, de Kort PLM, Sitskoorn MM. Subjective cognitive complaints after stroke: a systematic review. J Stroke Cerebrovasc Dis. 2014;23:408–420.

